# Human pangenomes resolve the evolution and mutational diversity of genomic disorder loci

**DOI:** 10.64898/2026.12.22.26371297

**Authors:** Lianting Fu, Junmin Han, Xiangyu Yang, Jieyi Chen, Shilong Zhang, Zhengtong Li, Zilan Luo, Zikun Yang, Kaiyue Ma, Da Lian, Feifei Zhou, Qiujin Xie, Zhendong Zhang, Ning Tang, Yiting Zhu, Jing Song, Yaoxi He, Siyuan Du, Juan Zhang, Shuyan Tang, Dongmei Xu, Liwei Fang, De Wu, Chentao Yang, Dongya Wu, Yongyong Shi, Qing Lu, Bing Su, Fritz J. Sedlazeck, Asian Pan-Genome Project, Human Pangenome Reference Consortium, Jian Wang, Feng Zhang, Qiong Xu, Guojie Zhang, Yafei Mao

**Affiliations:** Bio-X Institutes, Key Laboratory for the Genetics of Developmental and Neuropsychiatric Disorders, Ministry of Education, Shanghai Key Laboratory of Embryo Original Diseases, International Peace Maternity and Child Health Hospital, School of Medicine, Shanghai Jiao Tong University, Shanghai, China; Department of Child Health Care, Children’s Hospital of Fudan University, National Children’s Medical Center, Shanghai, China; State Key Laboratory of Genetic Evolution and Animal Models, Kunming Institute of Zoology, Chinese Academy of Sciences, Kunming, China; Yunnan Key Laboratory of Integrative Anthropology, Kunming, China; Bio-X Institutes, Key Laboratory for the Genetics of Developmental and Neuropsychiatric Disorders, Ministry of Education, Shanghai Jiao Tong University, Shanghai, China; International Peace Maternity and Child Health Hospital, Shanghai Key Laboratory of Embryo Original Diseases, School of Medicine, Shanghai Jiao Tong University, Shanghai, China; Rehabilitation Center, Jiangxi Children’s Hospital, Nanchang, China; Pediatric Neurorehabilitation Center, Pediatric Department, The First Affiliated Hospital of Anhui Medical University, Hefei, China; State Key Laboratory of Genome and Multi-omics Technologies, BGI Research, Shenzhen, China; Guangdong Provincial Key Laboratory of Genome Read and Write, BGI Research, Shenzhen, China; International Institutes of Medicine, The Fourth Affiliated Hospital, & Center for Evolutionary & Organismal Biology, Zhejiang University School of Medicine, Yiwu, China; Women’s Hospital, Zhejiang University School of Medicine, Hangzhou, China; Institute of Neuroscience, International Center for Primate Brain Research, Center for Excellence in Brain Science and Intelligence Technology (CEBSIT), Chinese Academy of Sciences, Shanghai, China; Human Genome Sequencing Center, Baylor College of Medicine, Houston, TX, USA; Department of Molecular and Human Genetics, Baylor College of Medicine, Houston, TX, USA; Department of Computer Science, Rice University, Houston, TX, USA; Institute of Medical Genetics and Genomics, Human Phenome Institute, Fudan University, Shanghai, China; Center for Comparative Biomedicine, Ministry of Education Key Laboratory of Systems Biomedicine, State Key Laboratory of Medical Genomics, Institute of Systems Biomedicine, Shanghai Jiao Tong University, Shanghai, China

## Abstract

Genomic disorders caused by microdeletions and microduplications are major contributors to developmental and neuropsychiatric diseases. However, their genetic basis and evolutionary origins remain poorly understood because their breakpoints often lie within complex, highly polymorphic repeats inadequately represented by a single linear reference genome. Here we develop a pangenome graph-based framework that annotates transposable elements, tandem repeats (TRs), and segmental duplications (SDs) across human haplotypes and measures the structural complexity of graph bubbles. Using this framework, we identify 402 common genic microdeletions and microduplications. In the *APOBEC3* cluster, for example, we resolve six structural haplotypes and their distribution across populations. Extending our analysis to rare genomic rearrangements, we integrate 132 genomic disorder regions from more than 500,000 patients and show that their breakpoints are significantly enriched for SDs, TRs, and structurally complex bubbles. Seventeen of these regions carry human-specific sequence expansions at their breakpoints. At three representative loci (2q13, 3q29 and 22q11.2), we resolve the haplotypes that predispose to recurrent rearrangements mediated by non-allelic homologous recombination (NAHR), confirm them in haplotype-resolved patient genomes and trace their evolutionary origins. Beyond NAHR, we identify non-recurrent rearrangements whose breakpoints are not consistently associated with repetitive sequences. In one 3q29-related case, meiotic recombination within a maternal pericentric inversion loop produced concomitant deletion and duplication, and we resolve the crossover sites to near base-pair resolution. Together, these results show that pangenomes provide a powerful way to elucidate both the genetic mechanisms and the evolutionary history of genomic disorders.

## INTRODUCTION

Genomic disorders are caused by structural rearrangements, mainly microdeletions and microduplications, that change gene dosage^1–4^. Their formation depends strongly on local genomic architecture. Recurrent rearrangements mostly arise through non-allelic homologous recombination (NAHR) between flanking segmental duplications (SDs)^5,6^. Non-recurrent events can instead arise through replication-based or end-joining mechanisms, often facilitated by complex repeat structures^6–9^. The substantial length, high sequence identity, and structural polymorphism of these repeats complicate their representation and analysis on a single linear reference genome^10–14^. We therefore still know little about how structural variations at these loci affect the risk of genomic rearrangement in different haplotypes.

Evolutionary history adds to this complexity. Many SDs at disorder-associated loci expanded during primate evolution^12,15,16^, and some human sequences at these loci have no orthologous counterpart in chimpanzees. These lineage-specific changes may have created the substrates that now mediate pathogenic rearrangements^17–20^. Inversion polymorphisms and other structural variants (SVs) that reorient flanking SDs are also linked to predisposition, suggesting that susceptibility differs between haplotypes^21–23^. Recent near telomere-to-telomere (T2T) human pangenome assemblies from the Human Pangenome Reference Consortium (HPRC)^24–26^, the Human Genome Structural Variation Consortium (HGSVC)^27,28^, and the Asian Pan-Genome Project (APG)^29^, together with complete primate genomes^30–32^, now allow these regions to be studied at haplotype resolution and across species.

Here, we combine near-T2T assemblies and pangenome graphs^24,25,27–29,33^ with primate comparative genomics^30–32^ and newly sequenced patient genomes to examine the structural and evolutionary basis of genomic disorders. We first annotate repetitive sequences and graph bubbles across human haplotypes. Using curated loci from more than 500,000 patients^2–4^, we assess the enrichment of these features at disorder-associated rearrangement breakpoints. We then identify sequence expansions relative to chimpanzee and use additional primate outgroups to tell human-specific gains apart from losses in other lineages. Finally, we study three representative loci in detail to explore the mechanisms behind recurrent and non-recurrent rearrangements and to trace the origins of predisposing haplotypes. Together, our results show that the evolution and population diversity of genomic architecture shape haplotype-specific susceptibility to genomic disorders.

## RESULTS

### Pangenome graph-based annotation of repetitive sequences

Repetitive sequences, including transposable elements (TEs), tandem repeats (TRs), and SDs, are computationally costly to annotate and hard to align across large population datasets. Pangenome graphs address this problem by providing a unified coordinate system^34–36^, so repeats can be annotated once and compared across individuals. We annotated TEs and TRs directly on the graph segments traversed by each haplotype path (Figure 1a; Methods). Compared with a single reference genome T2T-CHM13, this approach found 60,697 more TEs and 65,836 more TRs in the APGp1 pangenome^29^.

**Figure 1.**
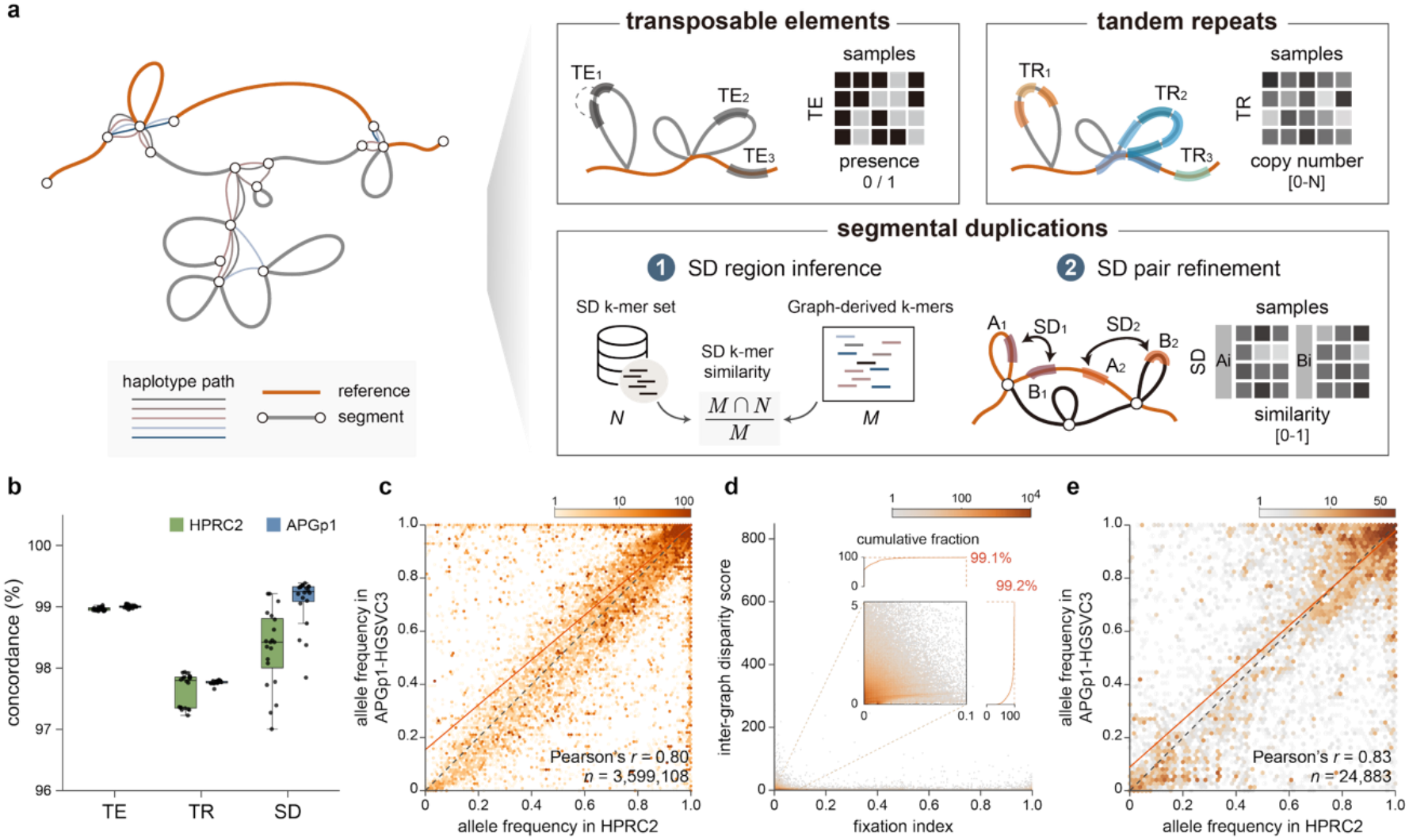
Pangenome graph-based annotation and benchmarking of repetitive sequences. (a) Schematic overview of the graph-based annotation framework for transposable elements (TEs), tandem repeats (TRs), and segmental duplications (SDs). TEs and TRs are annotated directly on graph segments traversed by haplotype paths, enabling their presence and copy number to be assessed across samples. SD annotation consists of two steps: (1) SD region inference, which identifies candidate regions by comparing graph-derived k-mers with a predefined SD k-mer catalog; and (2) SD pair refinement, which identifies duplicated regions and assesses their sequence similarity across samples. (b) Concordance between graph-based TE, TR, and SD annotations and conventional linear-genome methods (RepeatMasker, TRF, and SEDEF, respectively) across 40 haplotype-resolved assemblies (20 APGp1 and 20 HPRC2 haplotypes). (c) Allele frequency comparison between HPRC2 and APGp1-HGSVC3 across 3,599,108 matched TE loci (Pearson’s *r* = 0.80). (d) Comparison of TR variation between HPRC2 and APGp1-HGSVC3 using TR disparity score (TRDS) and fixation index (R_ST_). The inset highlights loci with R_ST_ <0.1 and TRDS <5, encompassing 99.1% and 99.2% of loci, respectively. (e) Allele frequency comparison between HPRC2 and APGp1-HGSVC3 across 24,883 matched SD pairs (Pearson’s *r* = 0.83).

To annotate SDs, we first built an SD k-mer catalog from 398 genome haplotypes. The number of core k-mers (those shared by >1% of haplotypes) leveled off as genomes were added, which shows that the catalog was close to saturation (Supplementary Figure 1; Supplementary Table 1). We next partitioned the graph into 1-kb windows and quantified the similarity of each window to the catalog. Using the resulting similarity matrix, we merged and extended adjacent windows to define SD regions along each haplotype path (Figure 1a; Methods). This approach identified an additional 118.28 Mb of SDs in APGp1 samples relative to T2T-CHM13.

We benchmarked our annotations at both the individual and population levels (Methods). At the individual level, comparisons with conventional methods (RepeatMasker^37^ for TEs, TRF^38^ for TRs, and SEDEF^39^ for SDs) across 40 randomly selected APGp1 and HPRC2 haplotypes showed 98.9-99.0% concordance for TEs, 97.2-97.9% for TRs, and 97.0-99.4% for SDs (false positive rates: 0.4-2.9%; Figure 1b; Supplementary Figures 2-3; Supplementary Tables 2-5; Methods). At the population level, repeat annotations were highly consistent between the two independently constructed graphs, APGp1-HGSVC3 and HPRC2, with 99.3%, 95.4%, and 96.1% of TEs, TRs, and SDs shared between the two graphs, respectively (Supplementary Figure 4). Population-level variation at these loci was also largely consistent between the two graphs. TE allele frequencies were strongly correlated between APGp1-HGSVC3 and HPRC2 (Figure 1c, Pearson’s *r* = 0.80).

Based on the TR disparity score (TRDS) and fixation index (R_ST_)^40,41^, copy number showed limited differentiation between the two graphs at 99.1% of TR loci (Figure 1d). Despite the challenges of aligning SDs across haplotypes, the graph-based framework enabled consistent comparisons of SDs, with highly correlated allele frequencies between graphs (Figure 1e, Pearson’s *r* = 0.83). Together, these results show that repeats can be accurately annotated on pangenome graphs, providing a unified coordinate system for downstream analyses.

### Common microdeletions and microduplications in human pangenomes

Graph bubbles have been used to detect large SVs and genic CNVs^25,42,43^, but their complexity has not been measured or systematically characterized. We therefore assessed bubble complexity based on block count, sample support ratio, and annotation completeness (Figure 2a; Supplementary Figures 5-6; Methods). After excluding sex chromosomes and poorly aligned autosomal regions (Supplementary Table 6), we classified 5,266 bubbles as simple (8.5 Mb) and 152 as structurally complex (56.6 Mb) (Figure 2b; Supplementary Tables 7-9; Methods). Outside these bubbles, the remaining 2.62 Gb was relatively syntenic in pangenomes. Because no ground truth is available, we compared bubble catalogs from the two independently constructed graphs (APGp1-HGSVC3 and HPRC2). Structurally complex bubbles were 99.1% concordant between them, and bubbles found in only one graph reflected differences in genetic diversity between the cohorts (Supplementary Figure 7; Supplementary Table 8). Our catalog also recovered 28.8-96.6% of previously reported large SVs or bubbles^25,44–46^ by count (83.3-99.7% by length; Figure 2c; Supplementary Figures 8-9; Supplementary Tables 10-11). Manual inspection revealed that 98.1% of the unrecovered sites showed no substantial structural variation across human haplotypes (Supplementary Tables 10-11). We next assessed repeat enrichment within 500 bp of bubble boundaries (Figure 2d; Supplementary Table 12). SDs and TRs were enriched 2.55-fold (*P* < 0.001, permutation test) and 2.89-fold (*P* < 0.001, permutation test), respectively. SD enrichment was particularly pronounced at structurally complex bubble boundaries (14.57-fold) compared with simple bubble boundaries (2.19-fold), whereas TEs showed no enrichment (*P* = 1, permutation test).

**Figure 2.**
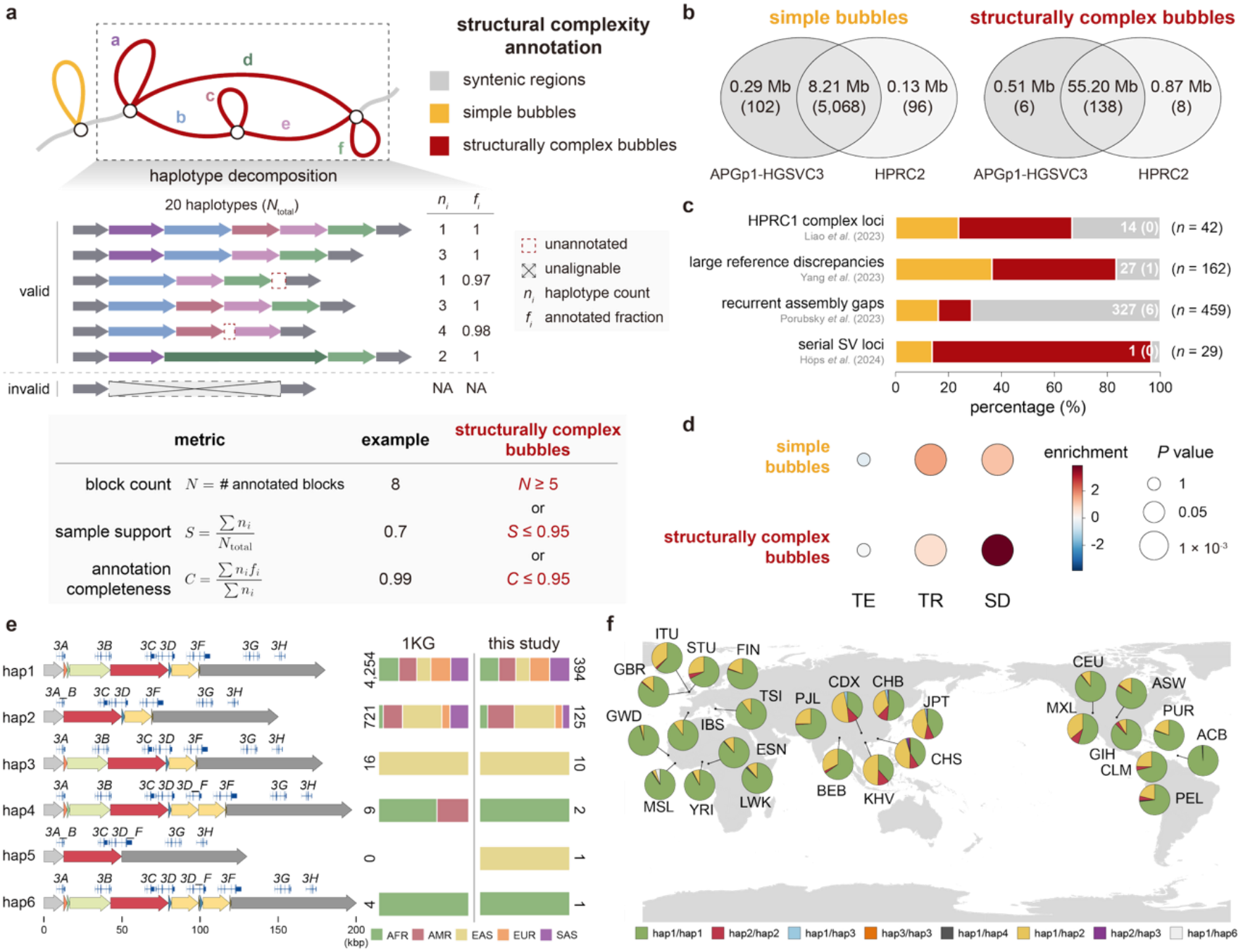
Structural complexity of the pangenome graph and haplotype diversity at the *APOBEC3* locus. (a) Schematic overview of the structural complexity annotation framework. Genomic regions are classified into syntenic regions (gray), simple bubbles (orange), and structurally complex bubbles (red). Haplotype paths are decomposed into annotated blocks, and three metrics—block count (*N*), sample support (*S*), and annotation completeness (*C*)—are calculated to assess structural complexity. Bubbles with *N* ≥ 5, *S* ≤ 0.95, or *C* ≤ 0.95 are classified as structurally complex bubbles. (b) Comparison of simple and structurally complex bubble catalogs between APGp1-HGSVC3 and HPRC2. Venn diagrams show the shared and graph-specific sequence lengths (Mb) and numbers of bubbles. (c) Composition of previously reported complex regions. Stacked bars show the proportion of reported regions overlapping structurally complex bubbles (red) or simple bubbles (orange), and unrecovered regions (gray), across four published datasets, with total reported counts (*n*) shown on the right. The counts of unrecovered regions are shown, with the corresponding false-negative counts in parentheses. (d) Enrichment of TEs, TRs, and SDs at the boundaries of simple and structurally complex bubbles. Circle colors represent log_2_-transformed fold enrichment, and circle sizes indicate *P* values (permutation test). (e) Structural haplotypes at *APOBEC3*. Left, six structural haplotypes decomposed from the pangenome graph, with arrows showing homology relationships; gene models shown above. Right, frequency and distribution of haplotypes across long-read assemblies and short-read genotyping from the 1000 Genomes Project. (f) Global *APOBEC3* haplotype distribution. World map showing the prevalence of *APOBEC3* haplotypes across 2,502 individuals from the 1000 Genomes Project. The *hap2* deletion haplotype is significantly enriched in East Asian populations.

Among bubbles of ≥1 kb, we identified 402 common genic microdeletions and microduplications (Supplementary Table 13; Methods). Of these, 90.5% overlapped events reported in our companion study^29^, which used gene homology annotations to detect genic CNVs. The affected genes, including *APOBEC3*, *C4A*, *C4B*, *PGA3*, *PGA4*, *PRAMEF* and *RHD*, were enriched for negative regulation of cell differentiation (adjusted *P* = 7.2 × 10^-17^), defense response to bacterium (adjusted *P* = 1.2 × 10^-4^) and others (Supplementary Table 14).

As a proof of concept, we examined the *APOBEC3* cluster. In T2T-CHM13, this cluster contains seven cytidine deaminase genes involved in antiviral defense, retroelement restriction, and cancer-associated mutagenesis^47,48^. Because of the high identity among its paralogs, the cluster is prone to NAHR. A known ∼30-kb deletion creates an *APOBEC3A*–*APOBEC3B* fusion gene associated with breast cancer susceptibility^47,49^. However, the full range of structural haplotypes at this locus had not been resolved.

We resolved six structural haplotypes (Figure 2e; Supplementary Figure 10; Supplementary Tables 15-16). The reference configuration (*hap1*) was the most common (allele frequency [AF] = 73.92%), followed by the ∼30-kb deletion (*hap2*; AF = 23.45%), whose breakpoints lie within homologous sequences, consistent with an NAHR-mediated origin (Supplementary Figure 11). *Hap3* (AF = 1.88%) carries a ∼1.6-kb deletion that does not affect the coding sequence. The rare haplotypes *hap4* (AF = 0.38%) and *hap6* (AF = 0.19%) carry ∼17.2-kb and ∼20.0-kb duplications, respectively. Gene models and promoter CpG methylation suggest that each encodes an extra *APOBEC3* copy (Supplementary Figure 12). *Hap5* (AF = 0.19%) carries a previously unreported ∼20.0-kb deletion that creates an *APOBEC3D*–*APOBEC3F* fusion gene.

Phylogenetic analysis indicated that the *hap2* deletion arose recurrently during human evolution (Supplementary Figure 13). To characterize the population distribution of these haplotypes, we adopted a short-read genotyping strategy that achieved 97% concordance with long-read assemblies and applied it to 2,502 individuals from the 1000 Genomes Project^50^ (Supplementary Figure 14; Supplementary Table 16; Methods). *Hap2* was enriched 3.4-fold in East Asian individuals (*P* < 2.2 × 10^-16^, Fisher’s exact test), and *hap3* was found only in East Asian populations (Figure 2f; Supplementary Figure 15).

Together, these results show that pangenome graphs can resolve structural haplotypes at common microdeletion and microduplication loci and reveal their evolutionary origins. Combined with short-read genotyping, they also provide markers for haplotype-resolved association studies.

### Structural diversity and sequence architecture at genomic disorder loci

The pangenome annotation gives us a unified coordinate system for testing how repetitive sequences and graph bubbles relate to the rare microdeletions and microduplications that cause genomic disorders. We integrated this annotation with genetic data from more than 500,000 patients^2–4^ and investigated the breakpoints of 132 genomic disorder loci (Supplementary Table 17). These breakpoints were significantly enriched for SDs (4.50-fold, *P* < 1 × 10^-4^, permutation test), TRs (1.77-fold, *P* < 1 × 10^-4^) and structurally complex bubbles (2.17-fold, *P* < 1 × 10^-4^), whereas no significant enrichment was observed for simple bubbles (*P* = 0.47) or TEs (*P* = 0.97; Figure 3a). These results suggest that genomic disorder loci carry structurally diverse haplotypes that predispose to recurrent rearrangements^6,21^.

**Figure 3.**
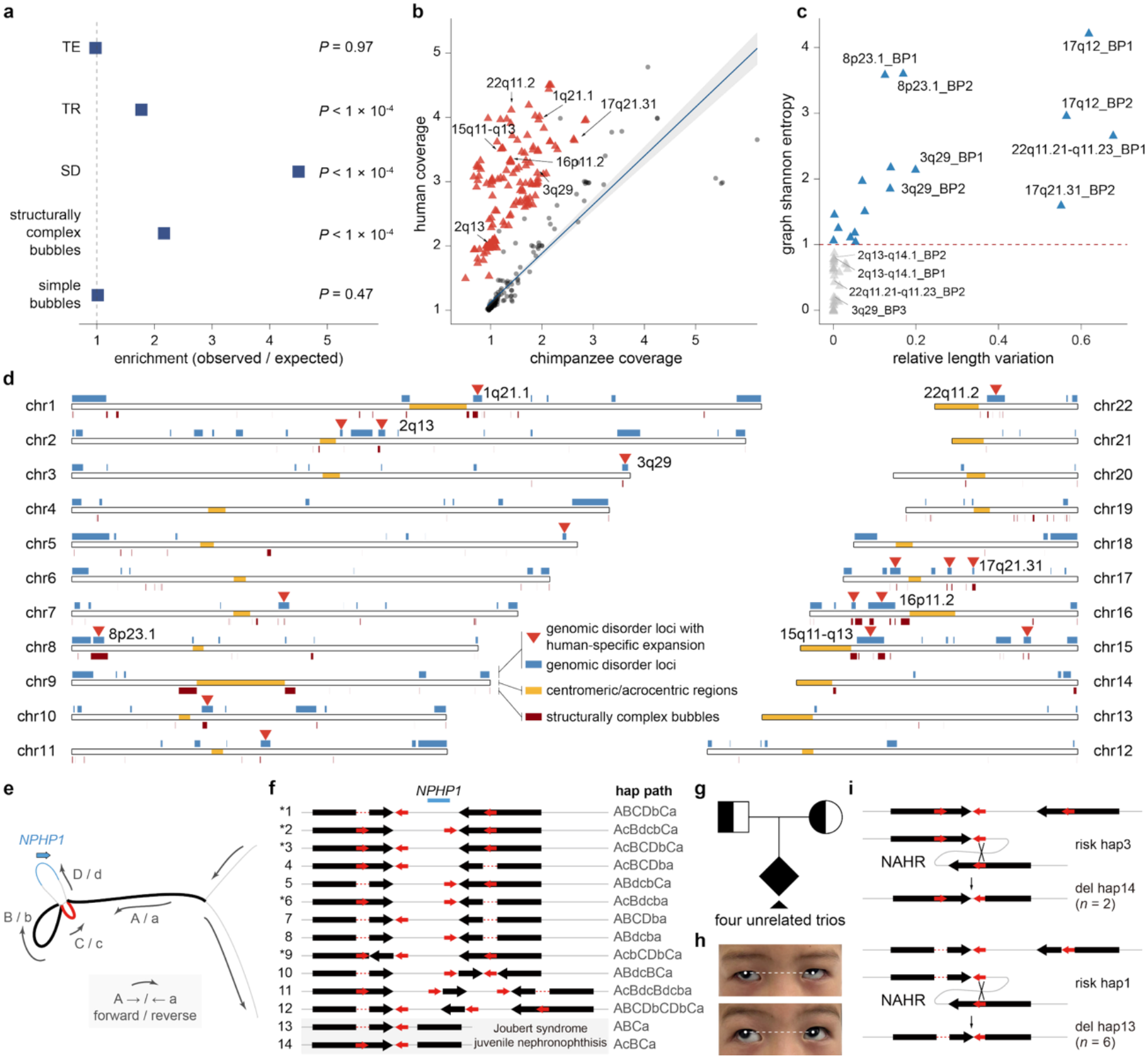
Structural diversity and sequence architecture at genomic disorder loci. (a) Enrichment of repetitive sequences and graph bubbles at genomic disorder loci. *P* values were calculated using permutation tests (Methods). (b) Comparative k-mer coverage between human and chimpanzee across 132 genomic disorder loci. Red triangles highlight regions with significant human-specific expansions, whereas black dots represent loci without lineage-specific expansion. All points correspond to genomic disorder regions. (c) Structural diversity of breakpoints at genomic disorder loci with human-specific expansions. The x-axis shows relative haplotype length variation, and the y-axis shows Shannon entropy derived from local PGGB graphs (Methods). Breakpoints with high structural diversity (Shannon entropy >1) are highlighted in blue. (d) Genome-wide distribution of structurally complex bubbles and genomic disorder loci on the T2T-CHM13 reference genome. Genomic disorder loci are shown above the ideogram (blue), with centromeric and acrocentric regions highlighted in yellow. Structurally complex bubbles are shown below the ideograms (dark red). Biomedically relevant loci with human-specific expansions are marked by red triangles, including 1q21.1, 2q13, 3q29, 8p23, 15q11–q13, 16p11.2, 17q21.31, and 22q11.2. (e) Schematic of the PGGB graph at the 2q13 locus. Arrows indicate segment orientation, with uppercase and lowercase letters denoting forward and reverse orientations, respectively. (f) Structural haplotypes at the 2q13 locus associated with Joubert syndrome and juvenile nephronophthisis. Arrows represent homologous segments, with gene annotations shown above. Risk haplotypes are marked with asterisks (*). *Hap13* and *hap14* represent deletion alleles associated with these disorders and are highlighted in gray. (g) Schematic pedigree representing four unrelated trios with 2q13 deletions, showing affected individuals (filled symbols) and heterozygous carriers of the deletion haplotype (half-filled symbols). Squares represent males, circles represent females, and diamonds indicate individuals of unspecified sex. (h) Ocular alignment defects observed in a patient with the 2q13 deletion. (i) Schematic of NAHR-mediated deletions at the 2q13 locus. Recombination between directly oriented homologous segments (red arrows) generates deletion *hap14* and deletion *hap13* from risk *hap3* and risk *hap1*, respectively.

We next asked whether human-specific sequences at these breakpoints could explain how such predisposing haplotypes arose in humans. Using T2T assemblies of great ape genomes^32^, we found sequences expanded in humans relative to chimpanzees at 17 genomic disorder regions, including 1q21.1, 2q13, 3q29, 15q11-13, 16p11.2, 17q21.31 and 22q11.2 (Figure 3b; Supplementary Figure 16; Supplementary Tables 18-19). Breakpoints carrying these expansions were much more structurally diverse than those without them among these regions. Of 26 breakpoints containing human-specific expansions, 14 (53.85%) were highly diverse, compared with only 1 of 18 (5.56%) breakpoints lacking such expansions (*P* = 1.01 × 10^-3^, Fisher’s exact test; Figure 3c; Supplementary Table 20; Methods). These results suggest that recently derived human sequences are especially prone to rearrangement. They may have created the structural diversity that gives rise to disease-predisposing haplotypes, linking recent human genome evolution to genomic disorder susceptibility^6,18^ (Figure 3d).

### Structural haplotypes predisposing to genomic disorders at three representative loci

To connect our genome-wide observations to disease, we examined three representative genomic disorder loci in detail. Each locus shows a different relationship between breakpoint architecture, structural haplotype diversity, evolutionary history, and the mutational mechanisms that generate disease alleles. At 2q13, recurrent inversions have made the two breakpoint regions of the microdeletion structurally similar. At 22q11.2, the breakpoint region carrying a human-specific duplication is far more structurally diverse than its ancestral partner. At 3q29, by contrast, a highly diverse breakpoint region is paired with a partner whose structure is fixed across human genomes.

#### Recurrent inversions create disease-predisposing haplotypes at 2q13

In an earlier work^18^, we showed that the 2q13 region, associated with Joubert syndrome or juvenile nephronophthisis^51,52^, carries four risk structural haplotypes that arose through human-specific duplications and inversions. Here, the entire region was annotated as a single 865-kb structurally complex bubble, with three of its four blocks traversed multiple times across individual haplotype paths (Figure 3e; Supplementary Figure 17; Supplementary Table 21). This pattern fits with recurrent NAHR-mediated inversions between the flanking inverted SDs, which repeatedly exchange sequence between the two predicted breakpoint regions. We also identified four additional structural haplotypes, one risk and three protective (Figure 3f; Supplementary Figure 18). Risk haplotypes were more common in East Asian populations than in other populations (odds ratio = 1.73, *P* = 0.012; Fisher’s exact test; Supplementary Figure 19; Supplementary Table 22).

To test the predicted risk haplotypes, we sequenced four probands with 2q13-associated disorders^53^, including two diagnosed with Joubert syndrome and two with juvenile nephronophthisis (Figure 3g; Methods). Both probands with Joubert syndrome exhibited neurodevelopmental delay and ocular misalignment (Figure 3h), with brain MRI revealing the characteristic molar tooth sign and an enlarged, bat-wing-shaped fourth ventricle (Supplementary Figure 20). We used PacBio HiFi sequencing at a mean coverage of 33× (Supplementary Table 23; Methods) to assemble the region, enabling us to map the microdeletion breakpoints at finer resolution (chr2:110,565,558-110,818,410) and to resolve eight deletion haplotypes across the four probands. Six of these derived from risk *hap1* and two from risk *hap3*, which matches our computational predictions of risk alleles (Figure 3i; Supplementary Figure 21).

#### A human-specific duplication underlies predisposing haplotypes at 22q11.2

The 22q11.2 region is one of the most clinically important genomic disorder hotspots^54,55^. Microdeletions at this locus cause DiGeorge or velocardiofacial syndrome, affecting approximately 1 in 2,000 to 1 in 4,000 live births^56–58^, whereas reciprocal microduplications are also associated with neurodevelopmental disorders^57^. In 80–90% of deletion cases, a recurrent ∼3-Mb deletion arises through NAHR between the flanking low-copy repeats LCR22A and LCR22D^54,55^. The structural complexity and evolutionary dynamics of these repeats make 22q11.2 a particularly informative locus for investigating how they shape susceptibility to genomic rearrangements^59–62^.

We mapped the two recurrent breakpoint regions, LCR22A and LCR22D, to two variable regions (22q11.2_var1 and 22q11.2_var2), which spanned a 427.7-kb structurally complex bubble and a simple bubble, respectively (Supplementary Figure 22). The two regions share SDs but differ in structure, which fits their known tendency to undergo NAHR. By dividing them into seven SD blocks, we identified 28 distinct structural haplotypes at 22q11.2_var1 and eight at 22q11.2_var2 (Figure 4a; Supplementary Table 24; Methods). Their diversity differed markedly: nine major haplotypes accounted for 91.6% of haplotypes at 22q11.2_var1, whereas a single haplotype accounted for 89.8% at 22q11.2_var2. Finer-scale analysis further resolved 108 and 14 haplotypes, respectively (Supplementary Figures 23-24), highlighting the substantially greater structural diversity at 22q11.2_var1.

**Figure 4.**
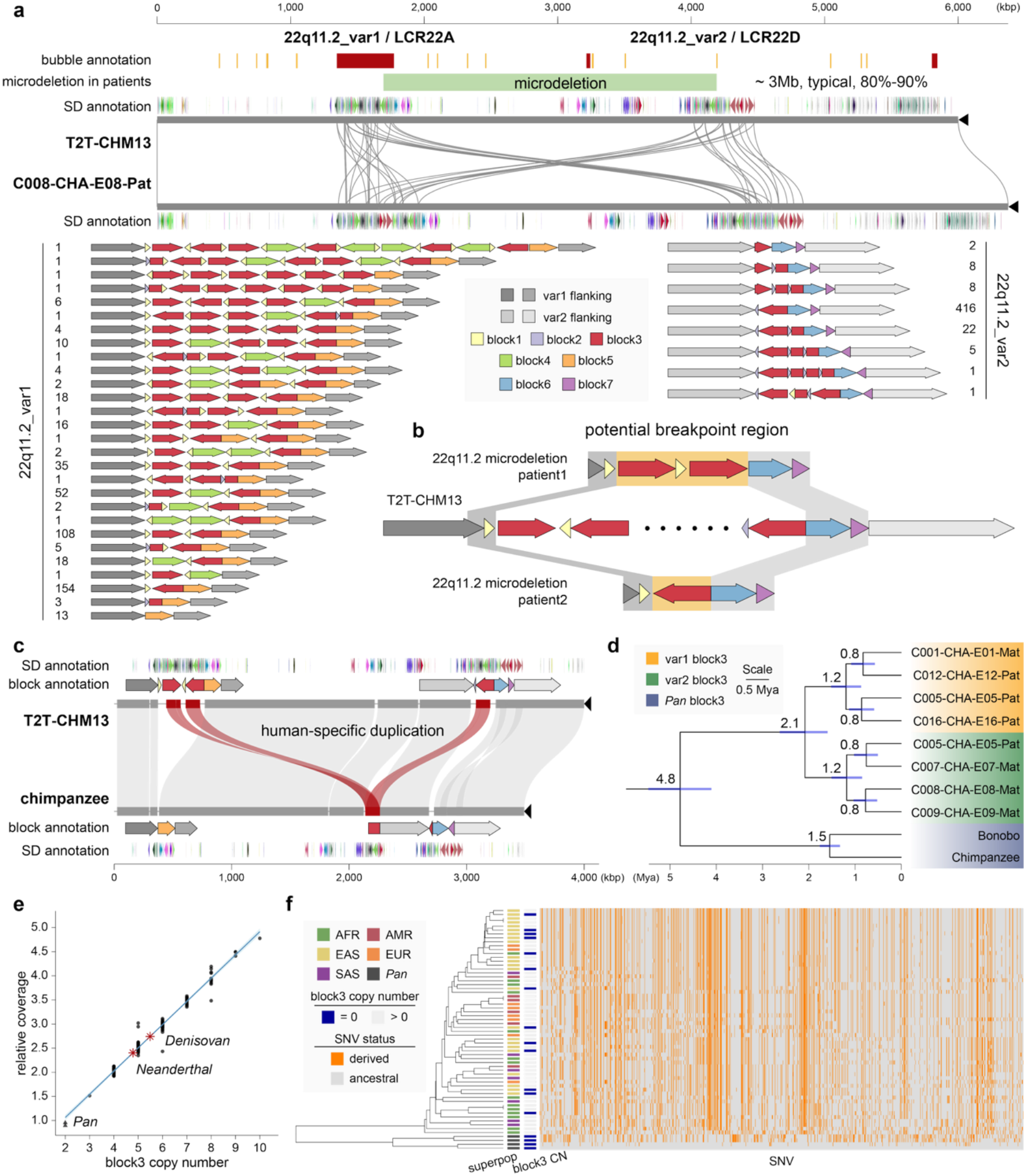
Structural haplotype complexity at the 22q11.2 locus and evolutionary origins of disease-predisposing haplotypes. (a) Genome complexity analysis at the 22q11.2 locus. Top: bubble annotations, patient-derived microdeletions and SDs are shown in parallel with the human genome synteny comparison. Structurally complex bubbles identified by our framework (red) coincide with 22q11.2_var1 (left), whereas simple bubbles (orange) coincide with 22q11.2_var2 (right). Bottom: decomposition of structural haplotypes shows substantially greater diversity and complexity at 22q11.2_var1 compared with 22q11.2_var2. Colored blocks represent homology segments. (b) Refinement of recurrent 22q11.2 microdeletion breakpoints. Syntenic alignments are shown in gray, with predicted breakpoint regions highlighted in orange. Patient genomes are displayed above and below the reference haplotype (center), showing that recurrent breakpoints consistently fall within a ∼150-kb homology block (block 3). (c) Comparative synteny between human and chimpanzee genomes shows that block 3 homology observed between 22q11.2_var1 and 22q11.2_var2 originated from a human-specific duplication event. Homology block and SD annotations are shown above and below the synteny alignments. (d) Phylogenetic analysis of block 3 sequences from humans and *Pan* indicates that the duplication occurred ∼2.1 million years ago. Divergence times are shown above nodes, with 95% confidence intervals (purple bars) estimated using BEAST2. (e) Concordance of read-depth–based relative coverage and assembly-based copy number (CN) estimates for block 3 across 129 modern human genomes (black dots) and two *Pan* genomes (chimpanzee and bonobo, black triangles). A strong correlation is observed (Pearson’s *r* = 0.99). Extension of this approach to archaic hominins reveals elevated block 3 CNs in both Denisovan and Neanderthal (red asterisks) compared with *Pan*, suggesting that the block 3 expansion predates the divergence of modern and archaic humans. (f) Structural haplotype phylogeny reconstructed from single nucleotide variants (SNVs) within flanking block 5 sequences. Blue labels (CN = 0) and gray labels (CN > 0) indicate block 3 CN status across clades. The phylogeny suggests that block 3 deletions in modern humans arose independently and recurrently, rather than being inherited from an ancestral haplotype shared with *Pan*.

Given that block 3 contains the sequence shared between 22q11.2_var1 and 22q11.2_var2, we hypothesized that it harbors the recurrent deletion breakpoints. To test this, we compared long-read assemblies from two unrelated individuals with DiGeorge syndrome^63^ with our predicted risk haplotypes. In both individuals, the deletion breakpoints fell within ∼150-kb block 3 (Figure 4b).

In the chimpanzee, bonobo, and gorilla, block 3 is present in the region corresponding to 22q11.2_var2 but absent from 22q11.2_var1, indicating a human-specific insertion at 22q11.2_var1 (Figure 4c). Phylogenetic dating places this duplication at ∼2 million years ago (95% confidence interval, 1.6–2.6 million years ago; Figure 4d). Copy-number estimates revealed elevated block 3 copies in archaic (Neanderthal^64^ and Denisovan^65^) and modern humans relative to non-human primates (Figure 4e), indicating that risk haplotypes containing block 3 at 22q11.2_var1 are derived and likely emerged prior to the divergence of modern and archaic human lineages.

We also identified one structural haplotype lacking block 3 entirely at 22q11.2_var1, observed on 13 assemblies (2 African and 11 East Asian; Figure 4a). Because it lacks the predicted breakpoint substrate, we classify this haplotype as putatively protective, in contrast to the 27 structurally distinct risk haplotypes that carry block 3 (Supplementary Figure 25). Their frequency did not differ significantly between African and East Asian populations.

These protective haplotypes could be ancestral configurations retained from the human–chimpanzee common ancestor, or they could have arisen through later loss of block 3. To distinguish between these possibilities, we reconstructed the evolutionary history of 22q11.2_var1 using block 5 sequences from humans and non-human great apes (Methods). Ten of the 13 protective haplotypes fell into separate clades (Figure 4f), suggesting that block 3 was deleted repeatedly during recent human evolution.

Together, these analyses localize the recurrent DiGeorge syndrome microdeletion breakpoint to a ∼150-kb homologous block. They also show that a *Homo*-specific duplication at 22q11.2 generated the structural complexity and diversity that underlie disease-predisposing haplotypes. Unlike 2q13, where the two breakpoint regions are structurally similar, the breakpoint regions at 22q11.2 are asymmetric: the region carrying the recent duplication is far more diverse than its ancestral partner. Recent duplications at this locus therefore appear to have increased the complexity of the human genome while also creating structural substrates for genomic disorders.

#### Mutational mechanisms and evolutionary history of predisposing haplotypes at 3q29

Microdeletions and microduplications at 3q29 are associated with neurodevelopmental disorders characterized by intellectual disability, developmental delay, and an increased risk of neuropsychiatric conditions^66,67^. To study how these rearrangements arise and where the predisposing haplotypes came from, we sequenced two probands carrying 3q29 rearrangements, together with both parents of one proband, and integrated these data with our pangenome analysis.

Recurrent 3q29 rearrangements cluster at two breakpoint regions, 3q29_var1 and 3q29_var2, which exhibit distinct structures in the pangenome graph. 3q29_var1 contains a 412.6-kb structurally complex bubble that overlaps two SD-rich segments (Supplementary Figure 26). Dividing this region into seven SD blocks and one TR block (D20S16) revealed 49 distinct structural haplotypes (12 with AF >1%; Figure 5a; Supplementary Figures 27-28; Supplementary Table 25). In contrast, 3q29_var2 has a single structural haplotype, made up of three SD blocks and one TR block (D20S16), and its structure is conserved and syntenic across human and *Pan*. Pairwise Jaccard distances between graph paths confirmed that 3q29_var1 is far more diverse than 3q29_var2 (Figure 5a). 3q29 therefore shows a pattern different from that at 2q13 and 22q11.2: a highly diverse breakpoint region paired with a structurally fixed partner.

**Figure 5.**
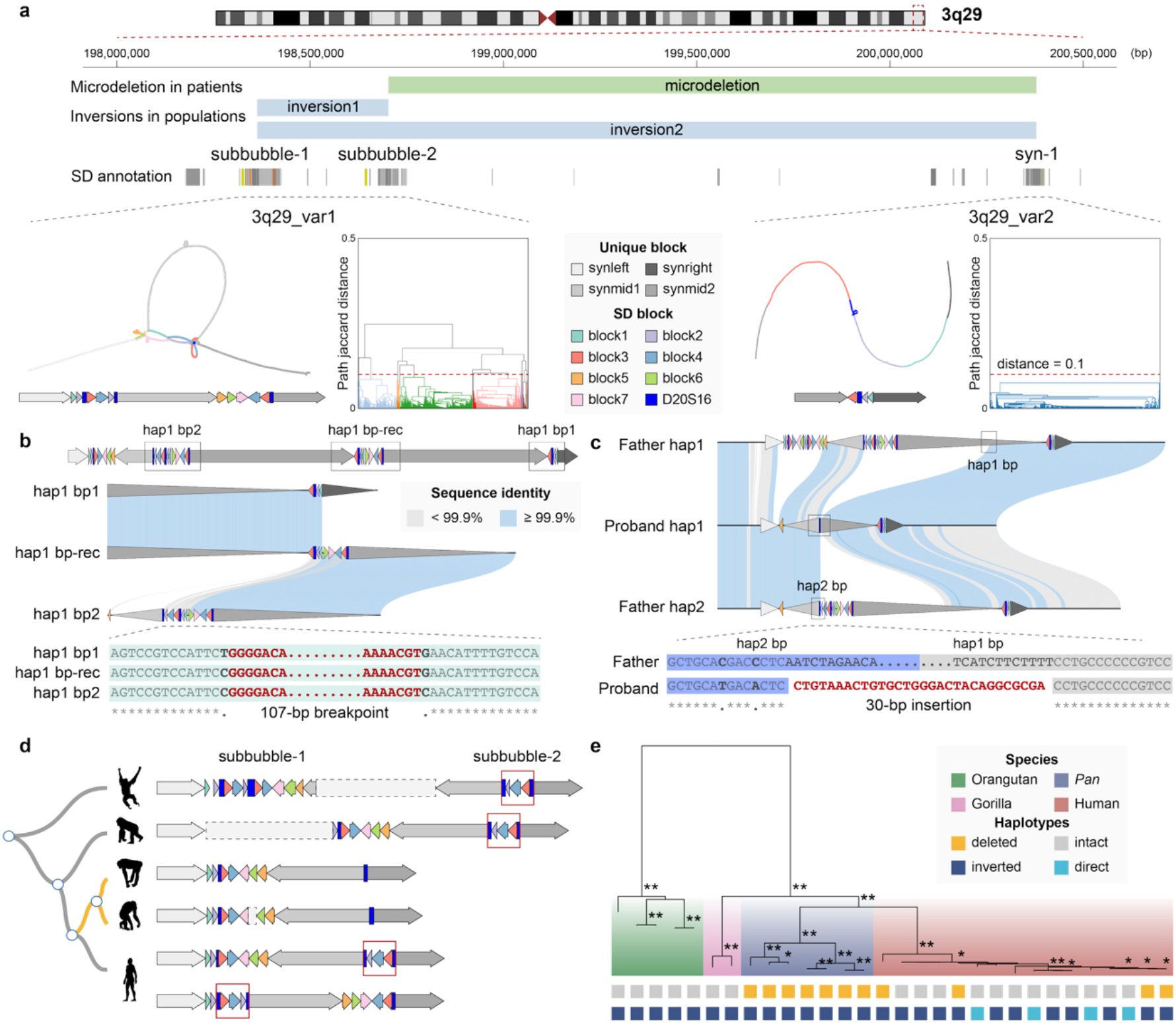
Rearrangement mechanisms and structural haplotype evolution at the 3q29 locus. (a) Genome complexity analysis at the 3q29 locus. Patient-derived microdeletions, population inversions, and segmental duplications (SDs) are shown at the top. PGGB graphs of two breakpoint regions (3q29_var1 and 3q29_var2) are shown below, together with corresponding haplotype clustering based on path Jaccard distances. Arrow diagrams show the segment composition and orientation of the T2T-CHM13 reference haplotype. (b) Recurrent duplication mediated by NAHR at the 3q29 locus. Homology block annotations (top) and syntenic alignments (bottom) show that recombination between *hap1 bp1* and *hap1 bp2* generates the recombinant *hap1 bp-rec*, with the breakpoint localized to a 107-bp interval within block 1. Gray and blue ribbons indicate sequence identity <99.9% and ≥99.9%, respectively. (c) Non-recurrent deletion at the 3q29 locus. Syntenic alignments of the paternal and proband haplotypes reveal a deletion with a 30-bp insertion at the breakpoint junction. (d) Structural haplotypes at 3q29_var1 across great apes. Comparative analysis of great ape genomes reveals a *Pan*-lineage-specific loss of SD blocks within subbubble-2 (red box). (e) Structural haplotype phylogeny reconstructed from unique block sequences (synmid1 and synmid2). The phylogeny reveals a *Pan*-lineage-specific deletion within subbubble-2, with deletions in modern humans arising independently and recurrently rather than being inherited from a shared ancestral haplotype. Subbubble-2 deletion status and synmid1 orientation are indicated below for each haplotype.

We first studied a proband clinically diagnosed with a 3q29 microduplication whose breakpoints had not been resolved. Using 41× HiFi and 19× ultra-long ONT reads (Supplementary Table 23, Supplementary Table 26), we generated a complete assembly of the proband’s chromosome 3.

Comparing this assembly with pangenome haplotypes revealed a 1.77-Mb microduplication that arose through NAHR within SD block 1 between sister chromatids of a single parental haplotype (Figure 5b; Supplementary Figure 29), with the breakpoints narrowed to a 107-bp interval. Re-analysis of a previously published 3q29 microdeletion^68^ placed its breakpoints in the same SD block 1 (Supplementary Figures 30-31). This suggests that block 1 is a shared substrate for recurrent rearrangements in both directions, producing both microdeletions and microduplications.

In the second proband, sequenced with the same strategy (50× HiFi and 17× ultra-long ONT; Supplementary Tables 23 and 27), we identified a ∼1.1-Mb non-recurrent microdeletion of paternal origin (Figure 5c). One breakpoint fell within the TR block of subbubble-2 at 3q29_var1 in paternal hap2. The other lay in a unique, syntenic sequence in paternal hap1 with no SD or other repeat annotation. We resolved the junction at base-pair resolution and found a 30-bp insertion with no exact full-length match in the paternal diploid genome assembly, consistent with an end-joining mechanism.

Together, these cases show that pangenome-informed assembly can resolve both recurrent and non-recurrent rearrangements at 3q29, at a resolution that earlier short- and long-read mapping against a linear reference could not achieve.

Finally, we traced the origin of the structural complexity at 3q29_var1 (Figure 5d; Supplementary Figure 32). Comparative analysis of great ape genomes revealed a *Pan*-lineage-specific loss of SD blocks within subbubble-2, which contains the patient breakpoints described above (Figure 5d). Phylogenetic analysis further showed that rare deletions of subbubble-2 arose independently and recurrently in modern humans, rather than being inherited from a shared ancestral haplotype (Figure 5e). These independent, lineage-specific gains and losses show that subbubble-2 has been repeatedly restructured during great ape evolution. The region that has been unstable over evolutionary time remains a hotspot for new rearrangements in humans today.

#### Meiotic crossover within a pericentric inversion loop generates concomitant deletion–duplication rearrangements

We also studied a proband with severe intellectual disability, epilepsy, and congenital heart defects (Figure 6a). Whole-genome sequencing had found both a 3q26.31–q29 duplication and a 3p26.3–p26.1 deletion (Supplementary Figure 33; Supplementary Table 26), but the underlying mechanism was unknown. We therefore used HiFi (39-47× coverage) and ultra-long ONT (18-65× coverage) reads to generate complete assemblies of chromosome 3 for the proband and both parents (QV = 66.70-79.49; Methods).

**Figure 6.**
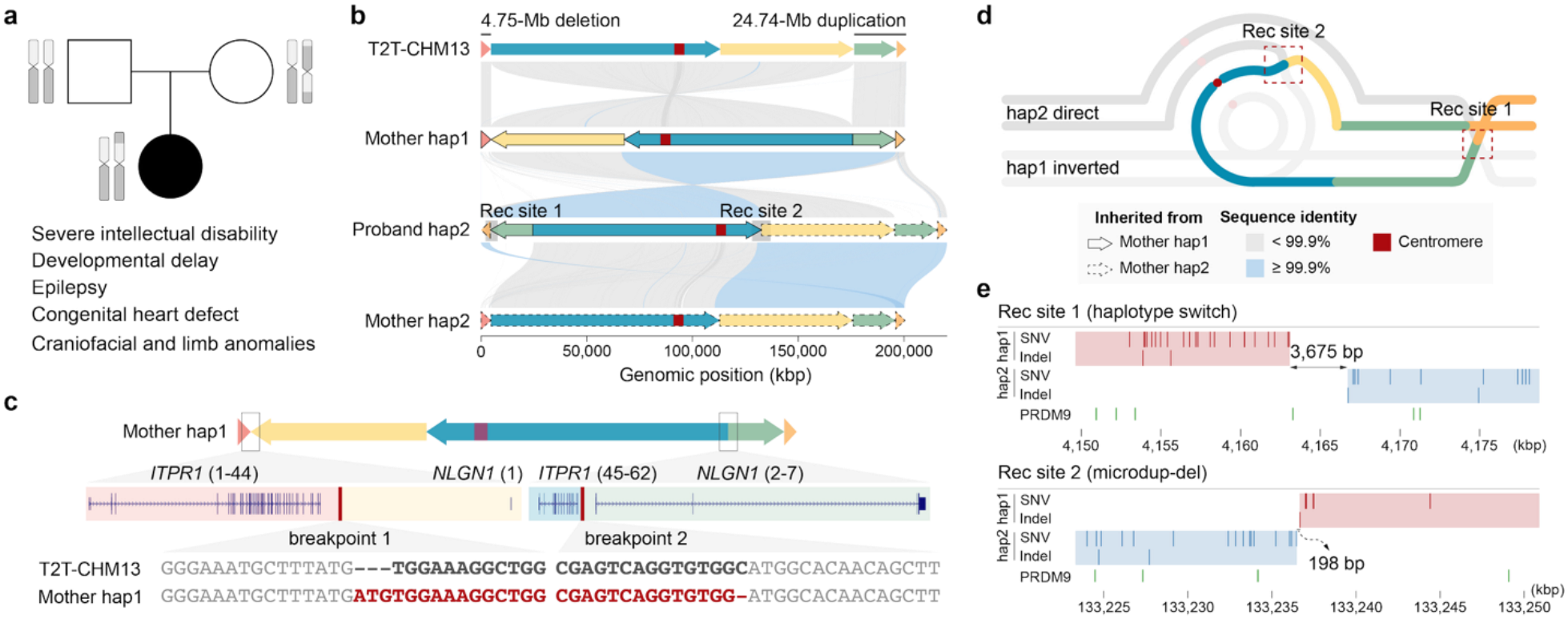
Sequence-resolved reconstruction of meiotic recombination within a maternal pericentric inversion loop. (a) Pedigree and clinical features of the proband carrying a recombinant chromosome derived from a maternal pericentric inversion. (b) Haplotype-resolved reconstruction of the recombinant chromosome. Syntenic alignments of T2T-CHM13, maternal haplotypes, and the proband haplotype reveal a 4.75-Mb deletion and a 24.74-Mb duplication, with the corresponding homologous sequence blocks displayed below. Solid and dashed outlines indicate segments inherited from the inverted maternal haplotype (Mother hap1) and the direct maternal haplotype (Mother hap2), respectively. Gray and blue ribbons indicate sequence identity <99.9% and ≥99.9%, respectively; red blocks mark the centromere. (c) Base-pair-resolved breakpoints of the maternal pericentric inversion within *ITPR1* and *NLGN1*. Breakpoint sequence alignments are shown below, revealing a 3-bp insertion at breakpoint 1 and a 1-bp deletion at breakpoint 2, consistent with an end-joining-mediated repair mechanism. (d) Schematic of meiotic recombination within a maternal inversion loop, generating a recombinant chromosome carrying concomitant deletion and duplication. The two recombination sites are indicated by red boxes. (e) Fine-scale mapping of meiotic recombination sites using haplotype-informative SNVs and indels. Haplotype switches localize Rec site 1 and Rec site 2 to 3,675-bp and 198-bp intervals, respectively. Predicted PRDM9-binding motifs are shown in green.

Comparison with T2T-CHM13 and human pangenomes showed that the mother carried a rare pericentric inversion of chromosome 3 (Figure 6b). No other pericentric inversion at this locus was found among 908 haplotypes from HPRC2, HGSVC3, and APGp1, suggesting that this variant is private or very rare. We resolved both inversion breakpoints at base-pair resolution. Neither was associated with SDs or other repetitive sequences (Figure 6c), consistent with an end-joining-mediated repair mechanism rather than NAHR^6^. Although the inversion breakpoints disrupt *ITPR1* (Figure 6c), a gene associated with spinocerebellar ataxia^69^, the mother has no clinical phenotype.

We next resolved the duplication and deletion breakpoints on the proband’s rearranged chromosome 3. Their structure fits a recombinant chromosome formed by meiotic crossing-over within the inversion loop in the heterozygous mother^70,71^ (Figure 6d). By comparing the proband’s assembly with both maternal haplotypes, we located two recombination sites. The first, refined to a 3.7-kb interval, marks a switch between maternal hap1 and hap2. The second, refined to 198 bp, produced the 24.74-Mb duplication and 4.75-Mb deletion (Figure 6e). Neither site overlapped repetitive sequences or structurally complex bubbles, nor did either show significant enrichment for PRDM9 binding motifs^72,73^ (*P* = 0.096 and *P* = 0.167, respectively; permutation test; Methods).

This case shows that high-quality pangenome resources and their annotations can effectively elucidate the mechanisms behind rare, non-recurrent genomic rearrangements that do not follow the recurrent NAHR pattern^6^. To our knowledge, it is also the first case in which the crossover sites within an inversion loop have been resolved at near-base-pair resolution in a patient.

## DISCUSSION

Pangenomes make it possible to study genome structure across the full range of human haplotype diversity^25,34,35,74^. Here, we built a pangenome graph-based framework that annotates repetitive sequences and structural complexity of graph bubbles across human haplotypes, and used it to study the structural and evolutionary basis of genomic disorders. By moving from a single linear reference to population-scale haplotype diversity, we resolved risk haplotypes and rearrangement mechanisms that were previously out of reach. We further show that human-specific sequence expansions provide the structural substrates for disease-causing rearrangements. These results link recent human genome evolution to susceptibility to genomic disorders.

Current pangenome graphs cannot reliably resolve highly repetitive sequences such as ribosomal DNA arrays, centromeres, and other satellite-rich regions, so our benchmarking was limited to alignable regions^27,34^. This has a limited impact on our analysis of known genomic disorder loci, most of which reside in alignable euchromatin, although this distribution may partly reflect limitations in clinical genetic testing. Some disorder loci contained structurally complex bubbles, such as 3q29. We resolved these by combining locus-specific graph refinement with targeted annotation. Using this euchromatic pangenome annotation, we identified 17 genomic disorder loci that carry human-specific sequence expansions. Each of the three representative loci we examined had a distinct evolutionary history, which points to complex, locus-specific mutational diversity across primate evolution and human populations. We have not yet characterized the remaining 14 loci. This is especially true for those with highly complex structural bubbles, such as 15q11–q13^75^ and 17q21.31^76^, which will require larger patient cohorts, careful manual curation, and improved graph-construction methods. Nevertheless, our examples suggest that recently derived human sequences have increased genome complexity and, at the same time, created structural substrates for genomic disorders. Whether these human-specific expansions have conferred adaptive advantages and how natural selection or genetic drift have shaped the frequencies of associated structural haplotypes in modern humans remain for future investigation.

Pangenomes are also a powerful way to study the mechanisms behind genomic disorders. Beyond the established role of SD-mediated NAHR^6^, our findings suggest a potential role for TRs as structural drivers of genomic rearrangements. Long-read sequencing can often place their breakpoints within the flanking SDs or TRs, but the structural complexity and diversity of these repeats complicate the interpretation of rearrangement mechanisms^12^. Pangenomes add a population-scale view of structural diversity at these loci^42^, which makes it possible to identify the haplotypes that predispose to disease alleles. Non-recurrent rearrangements present a different challenge, as their breakpoints and underlying mechanisms can vary between individuals^5,6^. Although we examined only two non-recurrent cases, we investigated their mutational mechanisms at the haplotype level with near-base-pair resolution. Notably, recombination within a maternal pericentric inversion loop produced concomitant deletion and duplication. The crossover sites did not coincide with repetitive sequences or predicted PRDM9 binding hotspots. This refines the long-standing inversion-loop model^70,71^ by showing that the structural configuration of a parental haplotype alone can drive pathogenic rearrangements without repeat-mediated homology. From a clinical perspective, identifying risk haplotypes and inversion configurations in parents could improve estimates of recurrence risk and inform genetic counseling. Pangenome-based annotation could also help clinical genetic diagnostics pipelines interpret breakpoints in complex regions that linear references miss.

### Methods summary

We performed pangenome graph-based annotation of repetitive sequences (TEs, TRs and SDs), integrating graph-path projection and k-mer-based homology detection to enable repeat annotation and comparison across human haplotypes. Graph bubble complexity was characterized using three metrics based on block counts, sample support ratio, and annotation completeness, enabling the classification of simple and structurally complex bubbles.

Genomic disorder loci were curated from three published datasets^2–4^, and enrichment of repetitive sequences and graph bubbles at their breakpoints was assessed using BEDTools^77^ and permutation tests. Human-specific expansions were identified through comparative k-mer analyses of human and great ape genomes. Structural diversity at genomic disorder breakpoints was quantified using Shannon entropy derived from local pangenome graphs constructed with PGGB^35^.

For locus-specific analyses (e.g., *APOBEC3*, 2q13, 3q29 and 22q11.2), structural haplotypes were reconstructed through local pangenome graph decomposition, with homologous block alignments using MUMmer^78^ and minimap2^79^ for further refinement. To investigate their evolutionary histories, sequences were aligned using MAFFT^80,81^, and phylogenies were reconstructed using IQ-TREE^82^ and BEAST2^83^. Structural haplotypes at the *APOBEC3* locus were genotyped using PanGenie^84^ and custom read-depth-based approaches.

Seven patients with genomic disorders were enrolled, including six probands from parent–offspring trios and one singleton. Written informed consent was obtained from all participants or their legal guardians, and the study was approved by the ethics committees of Shanghai Jiao Tong University, Children’s Hospital of Fudan University, and International Peace Maternity and Child Health Hospital (B20240542C, FDCH_2022-260 and GKLW-A-2025-132-01). Patient genomes were sequenced using PacBio HiFi, ultra-long ONT, Illumina, and Hi-C technologies, and assembled using hifiasm^85,86^ and Verkko^87^. Patient-derived rearrangement breakpoints were refined through sequence comparisons with pangenome resources. In particular, a case involving concomitant deletion and duplication associated with a maternal pericentric inversion was investigated through reconstruction of the recombinant chromosome and fine-scale mapping of meiotic recombination sites. All methodological details are provided in the Supplementary Information.

## Data Availability

Publicly available datasets used in this study are described in the Data Availability section of the manuscript. Patient sequencing data generated in this study are subject to controlled access due to privacy and ethical restrictions and are available from the corresponding authors for scientific research purposes, subject to institutional approval.

https://github.com/YafeiMaoLab/Pangenome-GenomicDisorders

## Data availability

Long-read human genome assemblies were obtained from three initiatives: the Asian Pan-Genome Project Phase 1 (APGp1, https://genome.zju.edu.cn/APG), the Human Pangenome Reference Consortium Releases 1 and 2 (HPRC1 and HPRC2, https://data.humanpangenome.org/assemblies), and the Human Genome Structural Variation Consortium Phase 3 (HGSVC3, https://www.internationalgenome.org/data-portal/data-collection/hgsvc3). Long-read non-human primate genomes were retrieved from NCBI and GitHub (https://github.com/marbl/Primates). High-coverage short-read Illumina sequencing data from 2,504 unrelated individuals were obtained from the 1000 Genomes Project (1KGP, https://www.internationalgenome.org/data-portal/data-collection/1000genomes_30x). Patient sequencing data generated in this study are subject to controlled access due to patient privacy and ethical restrictions and are available from the corresponding authors for scientific research purposes, subject to institutional approval.

## Code availability

Custom scripts used in this study are available at GitHub (https://github.com/YafeiMaoLab/Pangenome-GenomicDisorders).

## Acknowledgements

We thank the patients and their families for their participation and support in this project. This work was supported, in part, by the National Key Research and Development Program of China (2024YFC2707100 to Feng Zhang and 2025YFC3410300 to Y.M.) and National Natural Science Foundation of China grants (32625024, 32621004, 32370658 and W2623001 to Y.M.); by the “Shuguang Program” supported by Shanghai Education Development Foundation and Shanghai Municipal Education Commission (25SG17), the Natural Science Foundation of Chongqing, China (CSTB2024NSCQ-JQX0004), the New Cornerstone Science Foundation through the XPLORER PRIZE, the Shanghai Qiyuan Innovation Foundation and the Zhongying Young Scholars Program to Y.M.; and by the Shanghai Jiao Tong University Medical-Engineering Interdisciplinary Research Fund (YG2025ONA47) to X.Y. We thank the National Human Genome Research Institute for funding the following grants supporting the creation of the human pangenome reference: U41HG010972, U01HG010971, U01HG013760, U01HG013755, U01HG013748, U01HG013744 and R01HG011274, and the HPRC (BioProject ID: PRJNA730823). The computations in this paper were run on the Siyuan-1 cluster supported by the Center for High Performance Computing at Shanghai Jiao Tong University.

## Author contributions

Y.M. conceived the study. G.Z. provided APGp1 pangenome resources, and Qiong Xu contributed clinical patient data. J.H. performed pangenome-based repeat and graph bubble annotation. Lianting Fu and J.H. performed structural haplotype decomposition and genomic disorder locus analyses. Lianting Fu conducted genomic disorder association and patient genome analyses. J.H. and J.C. performed benchmarking analyses and pangenome validation. X.Y. and J.C. contributed to patient sample collection and sequencing. D.X., Liwei Fang, and De Wu collected patient samples associated with 2q13. N.T., Y.Z., J.S., and Qiong Xu collected patient samples associated with 3q29. S.Z., Zhengtong Li, Zilan Luo, Z.Y., K.M., D.L., Feifei Zhou, Qiujin Xie, Z.Z., Y.H., S.D., J.Z., S.T., Y.S., Q.L., B.S., F.J.S., J.W., and Feng Zhang contributed to additional analyses and project discussions. C.Y., Dongya Wu, and G.Z. provided genome assemblies from APG individuals. Lianting Fu, J.H., and Y.M. drafted the manuscript. All authors read and approved the manuscript.

## Consortia

Asian Pan-Genome Project, Human Pangenome Reference Consortium (Supplementary Information)

